# First predictions of suitable environment for the tick species *Hyalomma marginatum*, a primary vector of Crimean-Congo hemorrhagic fever virus (CCHFV), in the New World

**DOI:** 10.64898/2026.12.21.26368781

**Authors:** Ryan J. Harrigan, Henri A. Thomassen, Rachel V. Walters, Luděk Žůrek, Önder Ergönül, Megan Halbrook, Lisa E. Hensley, Anne W. Rimoin

**Affiliations:** Center for Tropical Research, Institute of the Environment & Sustainability, University of California, Los Angeles, CA, USA; Comparative Zoology, Institute for Evolution and Ecology, University of Tübingen, Auf der Morgenstelle 28, 72076 Tübingen, Germany; Zoonotic and Emerging Disease Research Unit, United States Department of Agriculture, Agriculture Research Service (USDA-ARS), Manhattan, KS, USA; Department of Microbiology, Nutrition and Dietetics, Czech University of Life Sciences, Prague, Czech Republic; Department of Chemistry and Biochemistry, Mendel University, Brno, Czech Republic; Koc University Isbank Center for Infectious Diseases (KUISCID), Istanbul, Türkiye; Koc University, School of Medicine, Department of Infectious Diseases and Clinical Microbiology, Istanbul, Türkiye; Department of Epidemiology, Jonathan and Karin Fielding School of Public Health, University of California, Los Angeles, CA, USA

## Abstract

Crimean-Congo hemorrhagic fever (CCHF) is a zoonotic disease (caused by Crimean-Congo hemorrhagic fever virus (CCHFV) with a complex life cycle involving reservoir vectors (ticks), asymptomatic hosts (domestic and wild vertebrates), transport vessels (birds), and secondary hosts, including humans. The emergence and spread of CCHF, particularly in southern and central Europe over the last decade, has provided a clear warning concerning continental movement of vectors and emerging pathogens in recent years. The primary vector of CCHFV is the tick *Hyalomma marginatum*, a broad-ranging species that is able to feed on a wide variety of animal hosts. While previous efforts have been made to model the distribution of this species in Europe under both current and future conditions, there have been no similar models developed for temperate regions in the New World. Here, we use species distribution models in a modern statistical framework to predict suitable habitat in this region for the first time. This work provides a template for risk assessment of this vector species that goes beyond a theoretical framework–while the species has not yet been established in the New World, sporadic introductions have already occurred, and are likely to increase in the future, concomitant with increased global connectivity and climate change. Understanding the geographic locations and ecological conditions likely to foster vector populations is a key first step in properly assessing and mitigating risk from vector-borne diseases that may be introduced via these species.

**Author Summary:** Crimean-Congo hemorrhagic fever virus (CCHFV) causes a severe, potentially fatal, disease (Crimean-Congo hemorrhagic fever; CCHF) in humans, and is re-emerging across the European continent. Wild and domestic animals typically do not show signs of CCHFV infection, limiting the ability to detect the virus prior to the occurrence of human infections. The re-emergence of this virus coincides with the spread of *Hyalomma marginatum*, a primary tick vector of CCHFV, into areas where it had not previously established, aided by animal trade, human travel, and long-distance movement of migratory birds. While *Hyalomma* ticks are not established in the Americas, several species have been inadvertently imported on human travelers, animals, and animal products. Here, we provide a first prediction of the suitability range for *H. marginatum* in North America given current climate conditions, and discuss the potential consequences for both animal and human populations should this vector become established. This work is presented as a standardized methodological framework that can be used to inform not only surveillance and mitigation measures for this species and disease, but for additional vector-borne pathogens whose ranges may shift from tropical to temperate regions under increasingly interconnected environments.

## Introduction

The emergence of Crimean-Congo hemorrhagic fever virus (CCHFV), particularly in southern and central Europe over the last decade, has provided a clear warning concerning the continental movement of tick vectors and vector-borne diseases into new locations as climate changes. Vectored primarily by ticks in the *Ixodidiae* family and genus *Hyalomma*, CCHFV was historically recovered from domestic animals in sub-Saharan Africa [1,2], but has also been found to be widely distributed in Asia, the Middle East, and eastern and southern Europe [3], largely occurring wherever a suitable vector species is also present. Recent data and predictions suggest that these vector distributions are shifting beyond the Mediterranean basin into more northern temperate territories [4], reflective of myriad vector-borne diseases moving northward (e.g. malaria, dengue fever, Zika virus) [5–8]. Particularly alarming in the case of CCHF is that while many mammalian hosts appear to be asymptomatic when infected, transmission to human populations can be dire—CCHF infections may develop into their hemorrhagic namesake, and have reported clinical case fatality as high as 30% [9]. Moreover, proximity to asymptomatic hosts and vectors in agricultural settings (as domesticated animals are slaughtered, or vectors are transferred to human hosts) makes for large at-risk human populations for CCHF, especially in regions with extended agricultural/wildland interfaces.

Previous research, spurred by the introduction of CCHFV, has provided estimates of the potential geographic distribution of *H. marginatum* in the Old World (Europe, Asia, and Africa) to better estimate the potential risk to human populations [4,10–12]. While these studies have identified several biotic and abiotic factors driving suitability of this vector (and with it, potential disease occurrence/intensity), projections to similar environments in the New World (North America) have yet to be made.

Several factors suggest this is not simply an academic exercise. First, introductions of exotic ticks to North America have repeatedly and regularly occurred on animals and animal products [13–15] and via human travel [16–18], including several *Hyalomma* species, among them *H. marginatum* [14]. Second, while the total environments of New World and Old World temperate regions are compositionally varied from one another, abiotic and vegetation characteristics overlap considerably across latitudinal bands suggesting that physiological tolerance alone would afford an introduced ectothermic invertebrate at least some chance of establishment. Examples of similar invertebrate introductions include the Balsam Woolly Adelgid (*Adelges piceae*) and the European earwig (*Forficula auricularia*), as well as cattle ticks (members of the *Rhipicephalus* genus) carrying the cattle protozoan parasites *Babesia bigemina* and *B. bovis*, that forced a half decade of eradication efforts to eliminate the vectors and vigilant surveillance methods to prevent further introductions [19–21]. Finally, dispersal by long-distance migratory birds that may remain uninfected and yet carry infected vectors much larger distances than the vectors themselves would travel, remain a realistic possibility for introduction of *H. marginatum* to the New World [22–26]. Across Europe, several migratory birds have been implicated in the transport of *H. marginatum* both within and between continents [22,23,27]. Afflicted species overwhelmingly belong to the order Passeriformes, but infestations of fledgling gulls have also been recorded [28].

In an increasingly interconnected world, and as *H. marginatum* continues to expand its range throughout Europe, understanding the risk this vector could pose in the New World is of utmost importance. Demonstrating the potential risk to the New World from such an introduction requires a detailed examination of the climatic and ecological conditions under which such an introduction could lead to an established population. Utilizing statistical and analytical improvements in species distributions models, we sought to estimate, for the first time, a relative habitat suitability model for *H. marginatum* in the New World under current climate conditions. Such a prediction could serve as a guideline for potential introduction hotspots, a framework for conducting informed surveillance efforts, and could help to mitigate economic and health risks should introduced populations ever establish.

## Methods

Our methods followed closely related work already established for the same vector species in the Old World [11]. Specifically, our work involved; 1) the assembly and filtering of occurrence records *H. marginatum* in the Old World, 2) the development of habitat suitability models based on these records and the environmental niche of the habitats under which it occurs in the Old World, and 3) the projection of this model to the environmental niche of the New World to estimate a relative suitability score for these environments where the vector has not yet been established.

### 1. Assembly and filtering of *H. marginatum* occurrence records

Occurrence records for *H. marginatum* were obtained from the Global Biodiversity Information Facility portal, an online database warehouse housing open access records on nearly 4B species occurrences across the globe [29]. A search was conducted using the terms “*Hyalomma marginatum*” and “*Hyalomma marginatum* C.L.Koch 1844” to exhaustively search for any records that might indicate occurrences of this species [30]. This combined search yielded a total of 4006 occurrence records, which was then further filtered in the following manner. First, records were removed that were missing or had obvious errors (e.g. not terrestrial, sign errors) in their associated geographic coordinates. Second, records were removed if the GBIF entry had mismatched names in the “species” and “taxonRank” columns. Third, all duplicate records were removed (only one occurrence was recorded regardless of whether the geographical location was listed during multiple time periods). Next, to reduce the potential effects of spatial autocorrelation due to the spatial clustering of records, we thinned our dataset using the ‘spThin’ package (version 0.2.0) in R [31], ensuring that records were at least 10 km apart. Finally, records falling outside a bounding box (created in QGIS [32]) with matching latitudinal constraints to our target projection area were excluded (see below). This filtering process led to the inclusion of n=1426 occurrence records for *H. marginatum* used in our modeling efforts (further split into training and testing sets, see below).

### 2. Model Calibration and Selection

We performed all species distribution modeling in the R statistical framework [33] using new code and a variety of existing packages. One of these recently developed packages, *kuenm2* [34], is the latest iteration of a suite of modeling tools used to quantitatively compare and assess performance of species distribution models, and was used to construct the original distribution models of *H. marginatum* in the Old World [11]. We used this modeling package and a set of similar environmental variables presented in this earlier work, with the following changes: 1) our initial predictor suite included the full set of (n=6) anthropogenically-derived Worldgrids data used in this earlier work (listed as “Set 4” there), but, 2) also included the set of 19 bioclimatic variables from the WorldClim data set (substituted for the 17 variables in the Chelsa data listed as “Set 1” that contained some artifacts and errors at the time of publishing) [35–37]. From this total list of 25 variables, a filtering was performed to remove variables that might express co-linearity during model calibration. This was done by running an initial model that included all variables, but then selectively removing any variables with Pearson’s Correlation Coefficient > 0.7 that ranked lower in variable importance: this process resulted in a set of 11 variables that capture unique variation in temperature, precipitation, and anthropogenic activity (see Table 1).

**Table 1.** List of final predictor variables used in model construction. Variables appearing in grey were available for predictions but were not selected in any of the top candidate models using the maxnet algorithm.

| **Variable** | **Description** | **Category** | **Source** |
|---|---|---|---|
| BIO4 | Temperature Seasonality | Temperature | WorldClim |
| BIO8 | Mean Temperature of Wettest Quarter | Temperature | WorldClim |
| BIO9 | Mean Temperature of Driest Quarter | Temperature | WorldClim |
| BIO10 | Mean Temperature of Warmest Quarter | Temperature | WorldClim |
| BIO12 | Annual Precipitation | Precipitation | WorldClim |
| BIO15 | Precipitation Seasonality | Precipitation | WorldClim |
| EVI | Enhanced Vegetation Index | Vegetation | WorldGrids |
| GLBACC | Accessibility | Anthropogenic | WorldGrids |
| NLIGHT | Nighttime Lights | Anthropogenic | WorldGrids |
| POPDEN | Human Population Density | Anthropogenic | WorldGrids |
| TOPOWET | Topographic Wetness | Precipitation | WorldGrids |

We then used these occurrence records and predictor variables to calibrate and construct our models for the probability of occurrence of *H. marginatum* in the Old World using both maxnet (an R-based version of the often used Maximum Entropy, or MaxEnt, algorithm [38]) and generalized linear models (glm). We performed these calibrations and model selections using the kuenm2 package in R [34], and used default settings except for the following during data preparation:

For maxnet runs, we used:

*prepare_data(algorithm = "maxnet",…, n_background = 10000, features = c("l","q","p","t","lq","lp","lt","qp","qt","pt","qpt","lpt","lqt","lqp","lqpt"),r_multiplier = c(0.1,1,2,3,5))*,

For glm runs, we used:

*prepare_data(algorithm = "glm",…, train_proportion = 0.7, n_background = 10000, features = c("l","q","p","lq","lp","qp","lqp")*,

This prepared data was then fitted on both maxnet and glm models using the *calibration* function in kuenm2, and results from each method were evaluated for suitable candidate models. Variable importance scores and final candidate models were then produced.

### 3. Projection of Models to the New World

Once model calibration and selection was complete, we used the final selected models to project the probability of occurrence of *H. marginatum* in the New World, as defined by our bounding box. While *H. marginatum* has been periodically introduced to North and Central America, there has not been a recorded established population of *H. marginatum* in this region. Therefore, this projection represents a theoretical distribution of this species in a new environment, and identifies the geographic and ecological boundaries of a potential distribution should an introduction occur. We used the identical suite of predictor variables to project both our final maxnet and glm models to our New World target area, and presented these probabilities as a cloglog (complimentary log-log transformation, standard for representing suitability estimates) distribution ranging from 0 to 1. Final representations of these projections for both the Old World and New World regions were the results of the mathematical average of candidate models for both Maxnet (n=7 candidate models) and glm (n=2 candidate models) algorithms.

To evaluate how the numerical output of our New World projections may best be interpreted for the presence or absence of *H. marginatum*, we created species distributions using two different thresholds computed from our models from the Old World. First, we used a very permissive ‘minimum training presence’ threshold, which is the minimum value for which all known species occurrences are predicted to be present. Any region above this threshold may be suitable, even if only barely so. We present maps that are clipped to 0 below the minimum training threshold and display continuously distributed model output above it. Second, we also used the more conservative ‘10-percentile omission rate’ threshold, which is the minimum value for which the 10% of the known occurrences with the lowest values are predicted to be absent. This approach removes regions with marginally suitable conditions, and focuses more specifically on regions where *H. marginatum* may most likely occur. These maps are presented as binary presence-absence maps.

## Results

### 1. Model Calibration and Selection

A total of 152,700 models were generated and assessed in the maxnet calibration procedure. Of those, a total of 3,495 models were removed because they had omission errors >10%, and a further 149,198 were removed because these models’ delta AIC scores were greater than 2. A total of seven models were retained as final, calibrated models from this method (Table 2).

**Table 2.**
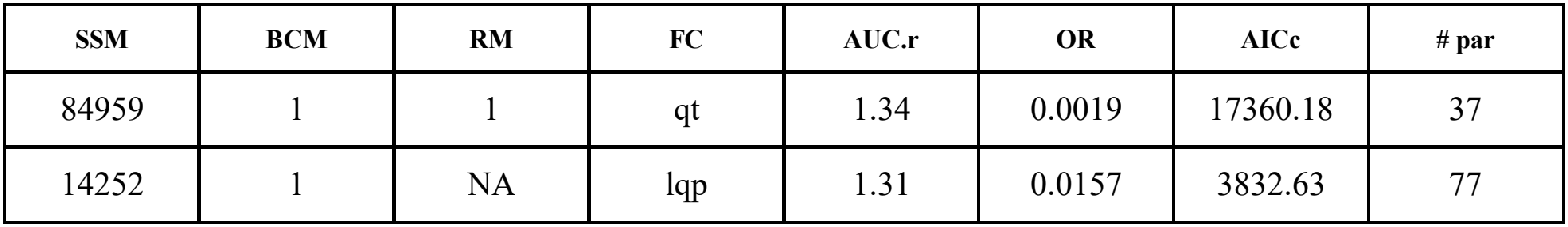
Highest ranking candidate models and their parameters (according to Akaike Information Criteria, corrected) for both Maxnet and glm algorithms. Columns are as follows: **SSM** (Statistically Significant Model Number), **BCM** (Best Candidate Model Rank), **RM** (Regularization Multiplier), **FC** (Feature Classes Used), **AUC.r** (Area Under the Curve Ratio), **OR** (Omission Rate @ 10%), **AIC.c** (Akaike Information Criteria, corrected), **# par** (number of parameters included in the model).

From our glm model calibration, a total of 14,252 models were evaluated, of which 413 were removed due to omission errors > 10% and a further 13,837 were removed because their delta AIC scores >2 (Table S1). Two models (one of each class of algorithm) were selected as final candidates, whose consensus was used in final model construction (Table 2).

### 2. Variable Response Curves and Importance for Top Candidate Models

Among our top candidate models, temperature seasonality (BIO4) was the top predictor under both maxnet and glm algorithms, with all candidate models (n=9) ranking this variable as the best predictor. Response curves for this variable indicate that as seasonality increases, probability of *H. marginatum* occurrence decreases, which is expected given this species’ southern European establishment. In all models, the relative contribution of temperature seasonality to the total model ranged from 30% to 40%, suggesting a strong influence of temperate seasonal patterns alone describing the occurrence of this species. Another variable representing mean temperature in the warmest quarter (BIO10) also contributed as a top explanatory contributor, ranking second or third among all variables in top candidate models. The response curves for this variable indicate that increased temperatures in these warmest periods of the year increase the probability of occurrence of *H. marginatum*.

Precipitation metrics also scored highly in rankings, with mean annual precipitation (BIO12) ranking as the second most important variable among all maxnet models (Fig 1). Increases in annual precipitation lead to higher probabilities of occurrence for this species, although response curves suggest a plateau effect of this variable on probabilities, such that further increases in precipitation (past ∼800 mm) did not lead to increased probabilities of occurrence (Fig. S4).

**Figure 1.**
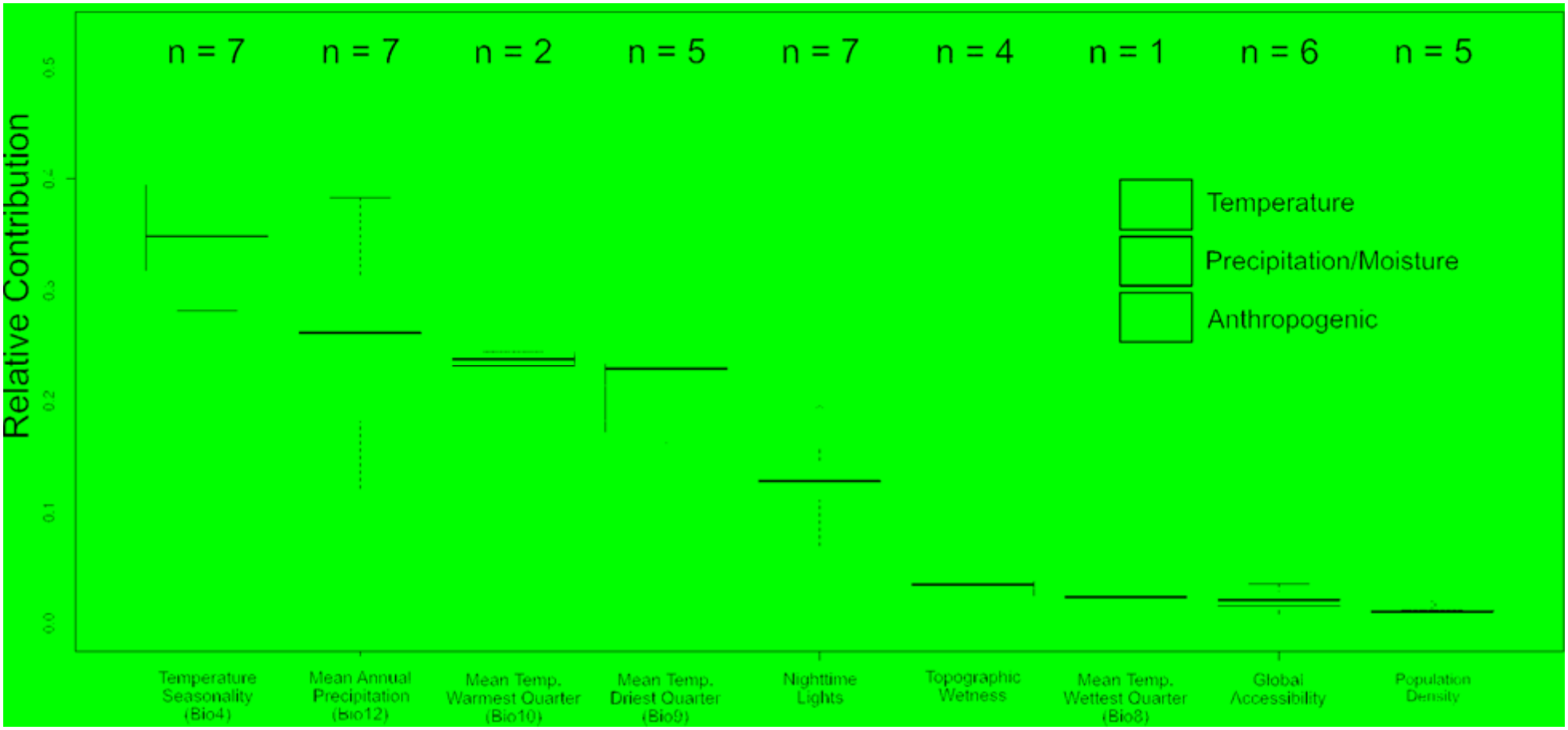
Variable importance scores for maxnet models (n=7) explaining the occurrence of *H. marginatum* in the Old World. A combination of climatic (temperature seasonality, maxes, and precipitation) as well anthropogenic factors (nighttime lights, accessibility) explain a large proportion of the variation seen in this species’ occurrence.

Anthropogenic influence also seems to influence the occurrence of this species in all top candidate models. Variables such as nighttime lights and global accessibility (a measure of travel time and physical access) each explained unique variation in our models (up to 13%, and appearing in all top candidate models). How the variables predicted the probability of occurrence of *H. marginatum* varied across our models, however. Generally, an increased amount of nighttime light activity increased the probability of occurrence of this species, whereas higher global accessibility scores lowered the probability of occurrence of *H. marginatum* (Fig S4). Important to note here is that global accessibility metrics estimate the friction to accessibility, such that higher scores represent more rural, inaccessible areas. The anthropogenic variables each suggest that this vector species is observed occurring in more urbanized, anthropogenically-influenced environments that meet previously established environmental conditions (low temperature seasonality, higher precipitation averages).

### 3. Prediction of *H. marginatum* in the Old World

Spatial predictions of *H. marginatum* in the Old World closely match those reported in Celina *et al*. 2023, and represent our current estimation of the distribution of this vector across much of the temperate regions on the European continent. High probability of occurrence was observed along more southern latitudes, likely reflecting the lower seasonality and higher temperatures in these regions that were identified as important ecological conditions in our suitability model. We observed high probability of occurrence particularly in Italy, Portugal, Turkey, and Greece, again confirming previous predictions [11] and supported by both recent occurrence of *H. marginatum* in these regions, as well as evidence of CCHF circulation in these southern regions of Europe [39,40].

The minimum value for a probability of occurrence where *H. marginatum* was actually observed (i.e. the minimum training threshold value) in our Old World models was 0.046. While probability of occurrence was predicted to be lower at higher latitudes in the Old World, probabilities above this threshold were found as far north as Scandinavia, including parts of Sweden and Finland. While *H. marginatum* has not been established in these regions, introductions have been made as far north as 60° N [41] and migrating birds have been observed carrying larvae and nymphs of this genus (*Hyalomma spp.*) as far north as Norway [42].

Signals of the anthropogenic influence on *H. marginatum* distributions are also apparent in these Old World predictions, with higher probabilities of occurrence estimated for urban centers in Baltic countries, as well as parts of Spain, France, and central Europe. Both in previous modeling efforts [11] as well as the ones presented here, layers representing anthropogenic activity, including global accessibility and nighttime lights, significantly helped to predict the distribution of *H. marginatum*. Lower human accessibility values (representing less friction to accessibility) were associated with increased probability of occurrence in this species, which may indicate a tendency for this vector to prefer more urban agricultural regions, but could also represent either a bias in vector collection closer to human settlements or in the reporting of vector observations.

### 4. Projection of *H. marginatum* in the New World

Our projection of the probability of occurrence of *H. marginatum* onto the New World estimates a highly suitable environment for this vector should it get introduced. Particularly, regions in the southeastern United States and central Mexico, and local regions along the Pacific Coast of Mexico, the United States, and Canada are highlighted as environmentally suitable for this vector species (Fig. 2, Figs. S6, S7). These regions are likely estimated as highly suitable given their low seasonality and warm summer temperatures. Probabilities of occurrence over the minimum training threshold occur as far north as the boreal forests of Canada (provinces of Alberta and British Columbia) and closely match the 60° N latitude range of introduction observed in Europe (see above), with this latitude representing the northernmost extent of Alberta and British Columbia. These regions may represent rather marginally suitable conditions, though, because the probabilities of occurrence fall below the 10-percentile omission rate threshold (Fig. S8). Even at this threshold, however, habitat is predicted to be suitable in coastal regions as far north as Newfoundland in the east and into British Columbia in the west.

**Figure 2.**
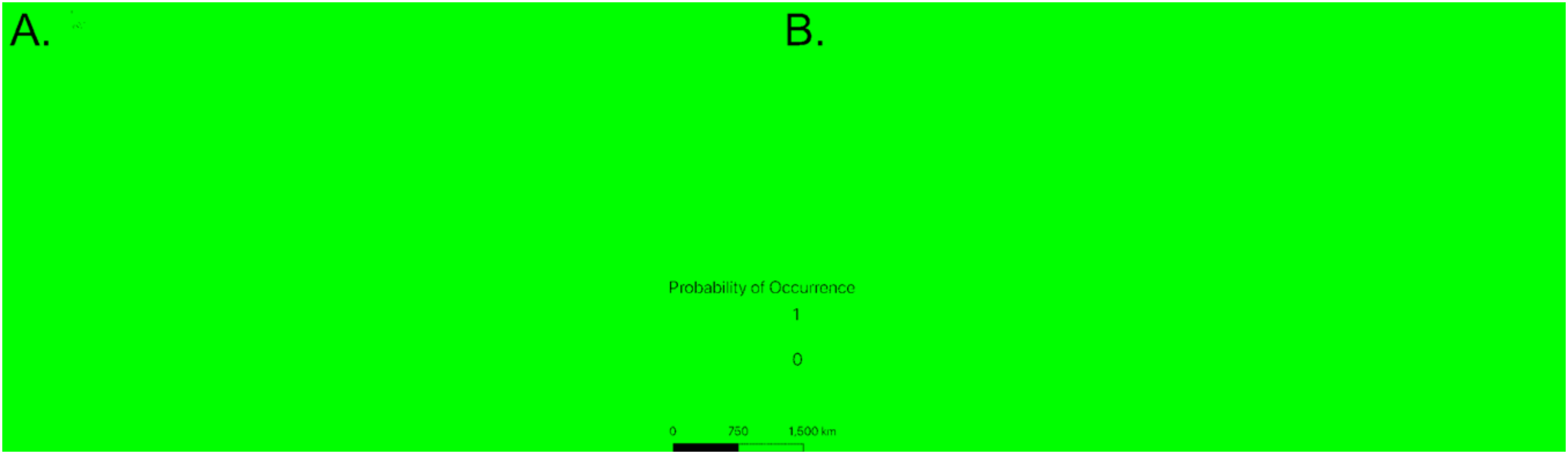
Ensemble predicted distribution of *Hyalomma marginatum* in the New World (A) based on models developed on the current distribution of this species in the Old World (B). Visualization represents the mathematical mean of results from Maxnet and GLM models as implemented in the *kuenm2* package in the R statistical framework.

Interestingly, our models estimate a higher average probability of occurrence in the New World as compared to the current distribution across an equally sized region in the Old World using the same calibrated model and parameters. For instance, mean suitability scores across the New World region (mean = 0.470, median = 0.497, s.d. = ±0.290) were higher there than in the equally sized prediction region across Europe and western Asia (mean = 0.328, median = 0.361, s.d. = ±0.198). Old World predictions, however, suggest an overall higher suitability across the continent as compared to the New World, with a sum of probabilities equal to 4.17 x10^6^ in the Old World as compared to 3.38 x10^6^ estimated in the New World for the same size region. Generally, a larger proportion of Old World predictions have some non-zero probability of *H. marginatum* when compared to projections of this species in the New World (Fig 2).

## Discussion

In this study, we present the first projections of *H. marginatum* occurrence in the New World using two different modeling algorithms (maxnet and glm) under unified, standardized model selection criteria. This modeling approach builds on a recent prediction of *H. marginatum* suitability in the Old World and expands upon this work using updated species occurrence records and by projecting the potential distribution of *H. marginatum* to the New World [11]. For instance, while our models predict similar hotspots in Southern and Central Europe to those presented in Celina et al. (2023), these new predictions display a broader range of habitat suitability throughout Europe than those previously published. A large proportion of the European continent is predicted to have mid- to high-probability of occurrence of *H. marginatum* under our model predictions (represented by the uniform “warm” colors, and high median probability values, Fig 2B), suggesting moderately suitable, yet extensive, conditions for this species as temperatures warm and seasonality is reduced across the continent, particularly in southern latitudes [4,12].

In the New World, our models project several regions of high suitability for *H. marginatum* (Fig 2A). In contrast to the more homogenous probability of occurrence estimated in the Old World, our predictions for this species in the New World suggest a more heterogeneic distribution, with some regions estimated to have higher suitability across a larger area than any Old World locations. Such hotspots (regions of predicted high probability of occurrence across an extended geographic region) of *H. marginatum* occurrence are predicted throughout the southeastern United States, Northeast, and parts of the Pacific Coast, as well as in central Mexico, although our models extrapolate to unsampled regions and can be assumed to be less robust in these latter regions (Figs. S6-S8, but see below). Notably, these regions, particularly the Southeastern and coastal regions of the continent, also have high human population densities, which may on one hand aid in early detection of a novel tick vector should they be introduced, but on the other represent a public health concern if a vector of a zoonotic disease were to be established in these regions.

A more general point to be highlighted here is the fact that observation bias for detection of *H. marginatum*, in fact any arthropod vector, may be inherent to large datasets such as GBIF [43], where population density or healthcare infrastructure may increase the likelihood of observation. This may explain why hotspots were predicted in more densely populated areas. Another explanation, however, may be that urban areas exhibit higher temperatures than surrounding rural areas, and temperature is likely a key factor in the distribution of *H. marginatum*. From a predictive standpoint, given these uncertainties, our models may not necessarily capture a true estimate of the ecological nichespace of the vector, but can still help to understand the risk of vectors, and the pathogens they carry, to public health.

While an established population of *H. marginatum* has not yet occurred in the New World, this species’ expansion throughout Europe, and dispersal into more temperate zones, raises concern for further distribution of the vector. Identifying the suite of ecological and anthropogenic factors that may drive the distribution of a vector of public health concern if established in a non-native region is not merely an academic exercise. In fact, exotic tick introductions into the New World already occur on a persistent, albeit irregular, basis. Among import records, several medically and veterinary important tick vectors have been detected including *H. rufipes*, a member of the *H. marginatum s.l.* complex and vector of CCHFV in Africa and Asia; and *Rhipicephalus appendiculatus*, a vector of Nairobi Sheep Disease virus (NSDV)/Ganjam virus and potential driver of CCHFV in Africa [13–15,18,44]. Other non-native arthropod vectors including *Haemaphysalis longicornis*, *Aedes aegypti*, and *A. albopictus* have established populations in the New World, the latter two being implicated in several arbovirus outbreaks and introductions since their establishment [45,46]. Introductions of these arthropods and the pathogens they vector to new regions and hosts, that do not have previous exposure nor immune competency, should serve as a stark reminder of the devastating effects that such introductions can have on wildlife and human populations [47]. Contributing to this concern is the fact that the regions predicted to have the highest probability of occurrence of *H. marginatum* in our models are home to some of the highest import-volumes among international ports within the United States [48]. Shipping centers in Savannah, Georgia, as well as Los Angeles, New York, and the Eastern coast of the continent receive imports from nearly all European and African countries, any of which could introduce exotic species to the continent.

While both the legal and illegal trade of animals and animal products remains an important path of introduction, the transport of non-native tick species by human travel is also a concern. Although the contributions of human travel to the spread of tick and tick-borne pathogens is not well characterized, several occurrences of international tick transport have been associated with human travel, investigations yielding detection of *Ixodes ricinus*, *Amblyomma coelebs*, and *R. pulchellus* [16,18,44,49]. Included in this are also several members of the genus *Hyalomma* including *H. marginatum* and related *H. truncatum* [14].

Alternatively, importation of this vector could occur under a more natural mechanism, whereby migratory birds transport these vectors along regular migratory routes or via vagrancy (long distance travel away from normal migratory routes due to storms and/or other natural phenomena) to non-native regions. Such introductions have already regularly occurred in the Old World via long-distance migrants [23], and several million migratory birds migrate between Europe and North America on an annual basis [50,51]. Although many of these species are primarily seabirds (e.g. terns, petrels), terrestrial species including the Northern Wheatear and Red Knots also move between these continents. The Northern Wheatear in particular has already been shown to be a competent transporter of the *H. marginatum* tick across long distances, including ocean bodies [23].

Although modeling approaches differed in their predicted probabilities, these differences were largely relegated to magnitude rather than geographic extent. Glm approaches predicted moderate probability of occurrence in the Mid-Atlantic region of the United States surrounding the Great Lakes, while maxnet models predicted high suitability in southern Mexico and through the Caribbean (Fig S6). Here, our models encounter southern latitudes not trained on in the Old World, but a few considerations should be taken here. First, *H. marginatum* is widely distributed throughout much of North Africa and West and Central Asia, so it is likely this species would persist in climates of Central America, particularly given the positive relationship we found between temperature seasonality and probability of occurrence. Second, we estimate similar distributions when clamping was applied to our predictions as compared to those with no restrictions applied (Figs S6, S7), suggesting these southern habitats are suitable for the species. Notably, low, but non-zero probability of *H. marginatum* occurrence was predicted in the upper Midwestern United States, throughout the Canadian Prairies, and into Canada’s Northern Territories in both approaches. While these regions may represent the northern front of suitability for *H. marginatum* in the New World, modeling and empirical work has suggested that under current climate conditions, this species may persist at any latitudes under 47° N in Europe [12,52]. While climate regions are different between continents, the 47° N parallel runs through much of the northernmost states in the USA.

Particularly alarming is the complicated secondary host cycle of this species, and the fact that as adults, large mammals, including humans, but also cattle, equines, and other domestic livestock, are often the preferred host for *H. marginatum*. Regions of highest predicted probability of occurrence for this vector in the New World extensively overlap with regions of highest calf and cattle production [53], including the southeastern United States and parts of California, suggesting not only a public health risk in these regions, but a significant financial risk to both the beef and dairy industry should this species gain a foothold on the continent.

It should be noted here that these models estimate the probability of occurrence of a single species according to its established realized niche in the Old World, and do so in the absence of other ecological factors, such as the occurrence of endemic vectors, primary and secondary hosts, or other biotic interactions that may inhibit or enhance habitat suitability. For instance, the morphologically similar North American endemic tick *Amblyomma americanum* has an established range similar to the higher suitability regions projected for *H. marginatum* in the New World along the eastern part of the continent, and northward expansion of this species has already been observed in the eastern United States and Canada [54,55]. Both climate and anthropogenic changes are likely to shift ectotherm habitat ranges dynamically, including native as well as non-native species. For instance, the tick species *Ixodes scapularis*, native to North America and the primary vector of *Borrelia burgdorferi*, the causative agent of Lyme disease, has been estimated to increase its range northward by nearly 50 km per year due to rapid climate change [56]. In addition, the invasive exotic tick *H. longicornis* has shown a rapid and aggressive expansion throughout the United States since its first detection in 2017, in part due to environmental change and host movement (i.e. migratory birds) [57,58]. More difficult to assess is how perturbations such as forest fires, habitat fragmentation, and urbanization may also shift both native and non-native tick distributions [59–61].

## Conclusions

We identified the climatic and environmental range of the tick *H. marginatum*, the primary vector of Crimean Congo Hemorrhagic Fever virus (CCHFV), across its current range in the Old World, while simultaneously translating those findings to estimate the probability of occurrence of this species in the New World should populations be established. Regions of low temperature seasonality and high rainfall, with high accessibility and human population densities, were identified as particularly suitable for this species. These regions also harbor both small and large mammal populations, including domestic livestock, conducive to completion of all life cycle stages of the tick species. While factors such as pathogen transmission, vector competition, and the effects that short- (forest fires, land-use changes) and long-term (climate warming) changes may have on the theoretical range of this species need to be further explored, the projections presented here can serve as a roadmap for surveillance and monitoring efforts. We are hopeful that this work will also provide impetus for further research and understanding of how identifying potential routes of introduction and establishment of vectors and pathogens of public health concern can be pre-emptively understood such that preparedness can be maximized in a rapidly changing world.

## Data Availability

All data produced are available online at Global Biodiversity Information System (https://www.gbif.org)

## Acknowledgements

The authors would like to thank Dr. Nicole Hoff, Sydney Merritt, and two anonymous reviewers for their comments and edits on earlier drafts of this work. They would also like to thank the Rimoin, Žůrek and Ergönül research groups for their continued collaborations and discussion about this work.

## Author Contributions

Conception: Ryan J. Harrigan, Henri A. Thomassen, Luděk Žůrek, Önder Ergönül, Megan Halbrook, Anne W. Rimoin

Formal Analyses: Ryan J. Harrigan, Henri A. Thomassen, Rachel V. Walters

Investigation: Ryan J. Harrigan, Henri A. Thomassen, Rachel V. Walters

Supervision: Lisa E. Hensley, Anne W. Rimoin

Writing – original draft: Ryan J. Harrigan, Henri A. Thomassen, Rachel V. Walters

Writing – review and editing: Ryan J. Harrigan, Henri A. Thomassen, Rachel V. Walters, Luděk Žůrek, Önder Ergönül, Megan Halbrook, Lisa E. Hensley, Anne W. Rimoin

## Supplemental Information

**Table S1.** Top candidate models and their parameters for maxnet and glm algorithms. These nine models were ensembled to create final predictions of *H. marginatum* in the Old World, as well as projections of this species in the New World (Fig 2). Columns are as follows: **SSM** (Statistically Significant Model Number), **BCM** (Best Candidate Model Rank), **RM** (Regularization Multiplier), **FC** (Feature Classes Used), **AUC.r** (Area Under the Curve Ratio), **OR** (Omission Rate @ 10%), **AIC.c** (Akaike Information Criteria, corrected), **# par** (number of parameters included in the model).

| **SSM** | **BCM** | **RM** | **FC** | **AUC.r** | **OR** | **AICc** | **# par** |
|---|---|---|---|---|---|---|---|
| 84959 | 1 | 1 | qt | 1.34 | 0.0019 | 17360.18 | 37 |
| 67029 | 2 | 1 | lt | 1.37 | 0.0018 | 17360.48 | 32 |
| 128107 | 3 | 1 | lqt | 1.37 | 0.0018 | 17360.48 | 32 |
| 130410 | 4 | 1 | lqt | 1.37 | 0.0037 | 17360.49 | 35 |
| 87568 | 5 | 1 | qt | 1.34 | 0.0028 | 17360.89 | 39 |
| 70347 | 6 | 1 | lt | 1.36 | 0.0046 | 17361.46 | 38 |
| 97570 | 7 | 1 | pt | 1.40 | 0.0028 | 17361.67 | 34 |
| 14252 | 1 | NA | lqp | 1.31 | 0.0157 | 3832.63 | 77 |
| 14250 | 2 | NA | lqp | 1.32 | 0.0102 | 3833.84 | 65 |

**Figure S1.**
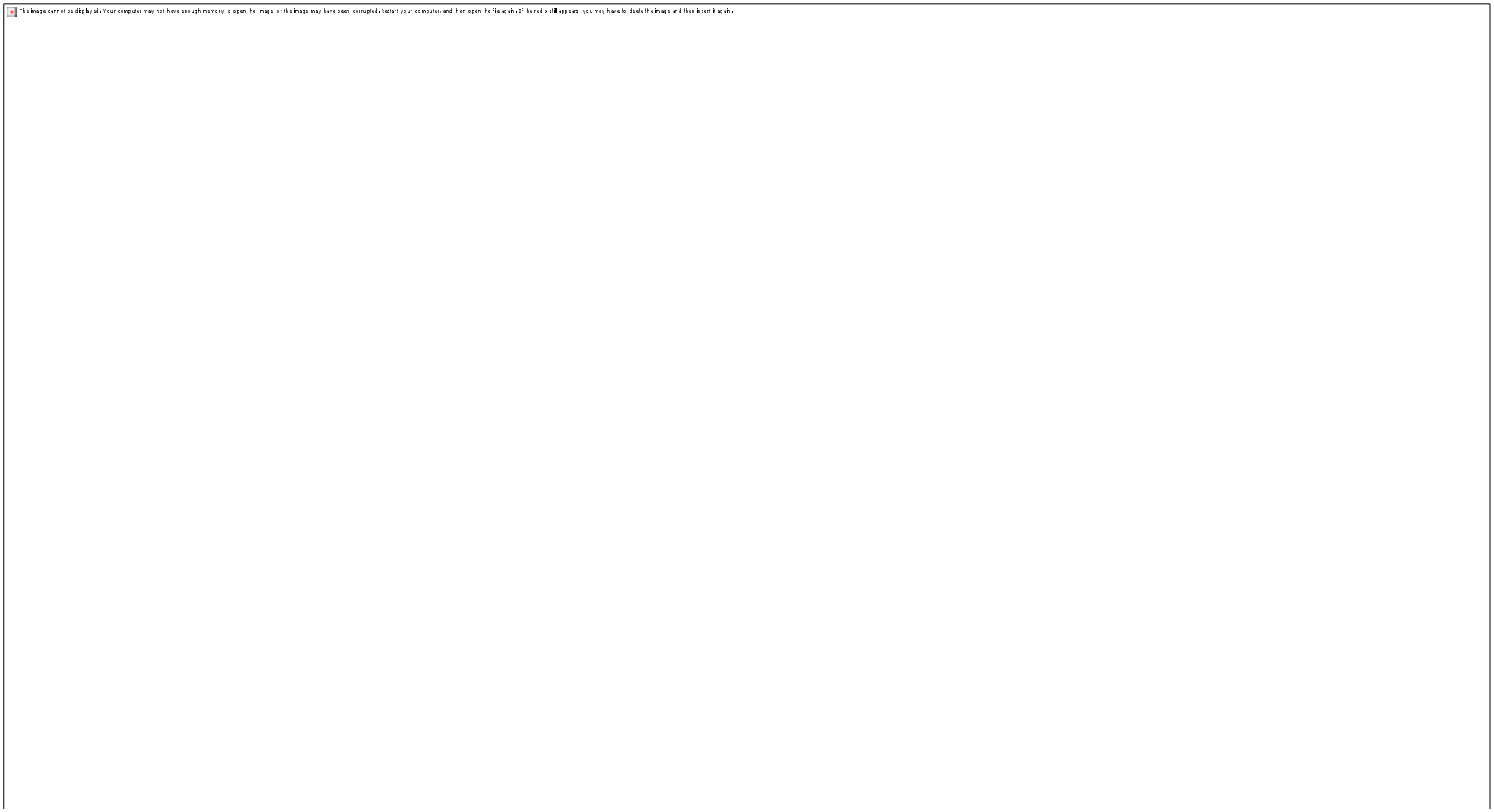
Variable importance scores for glm models (n=2) explaining the occurrence of *H. marginatum* in the Old World. A combination of climatic (temperature seasonality, maxes, and precipitation seasonality) as well anthropogenic factors (nighttime lights, accessibility) explain a large proportion of the variation seen in this species’ occurrence, and mirror those reported for maxnet models presented in Fig.1.

**Figure S2.**
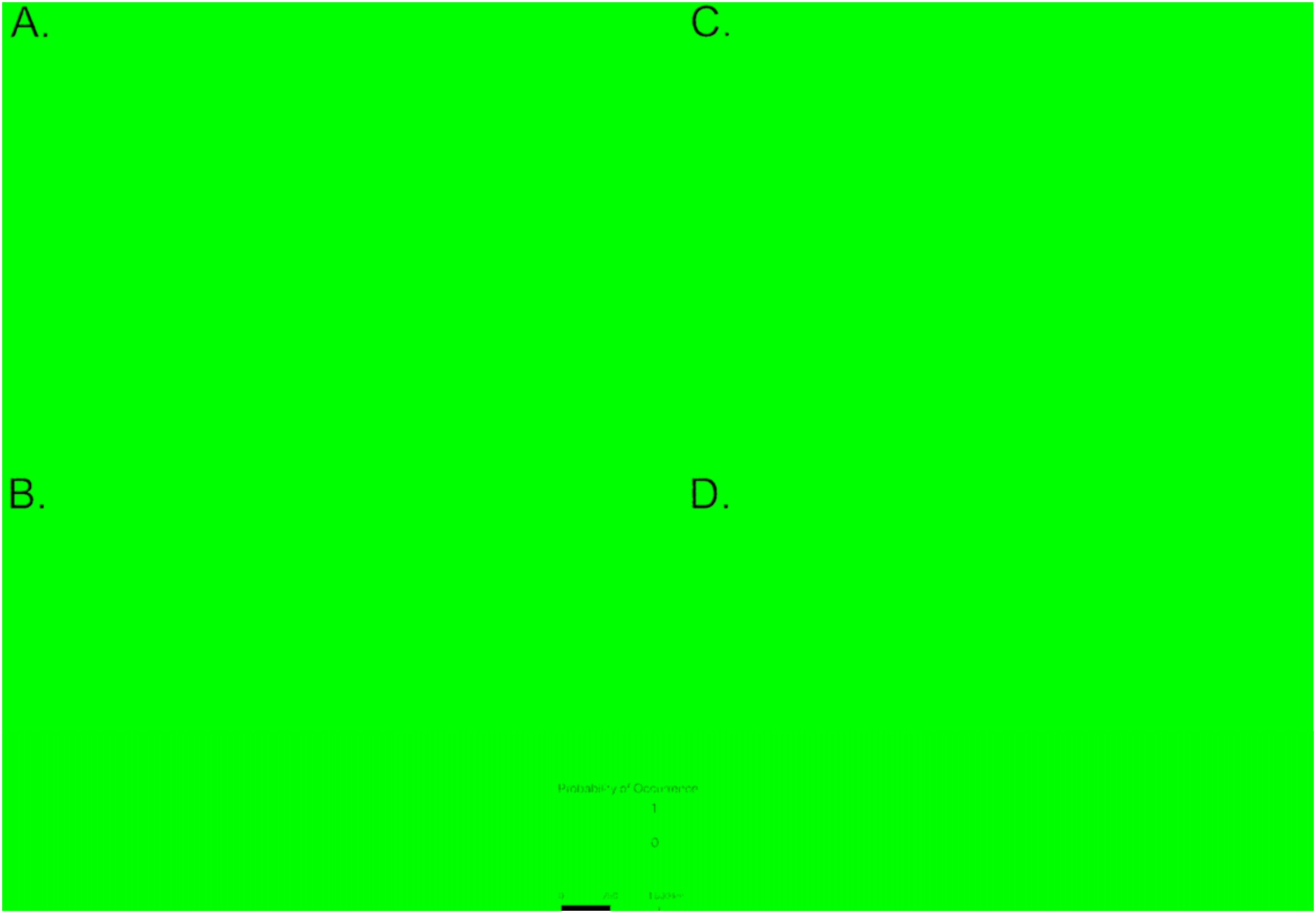
Predicted distribution of *Hyalomma marginatum* in the New World (A,B) based on models developed on the current distribution of this species in the Old World (C,D). Models were developed using either Maxnet (A,C) or GLM (B,D) as implemented in the kuenm2 package in the R statistical framework.

**Figure S3.**
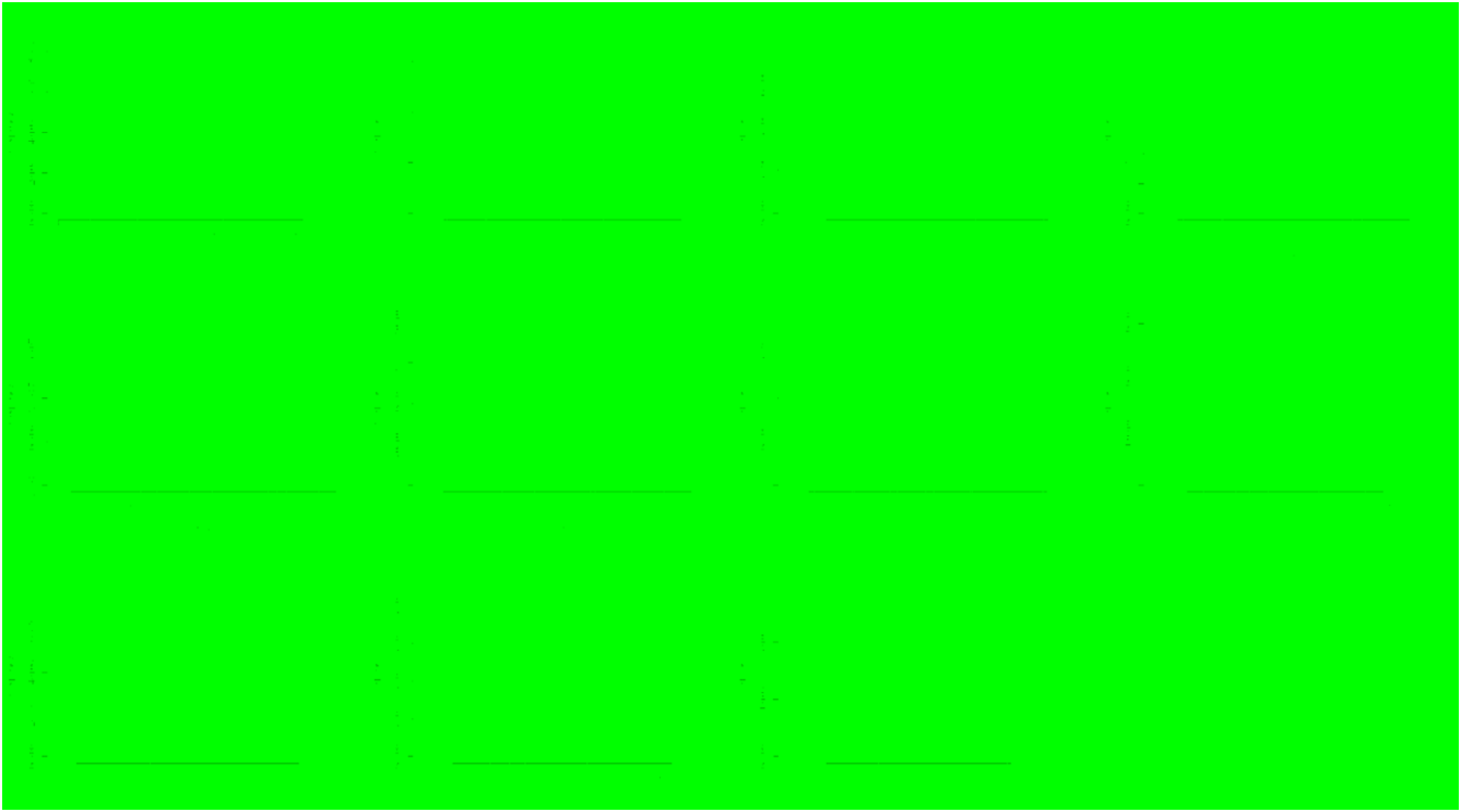
Environmental variables total variation (grey) as compared to sampled variation (green). Results indicate samples location represented real environmental conditions and that models were not projected to environment types that were not present in training.

**Figure S4.**
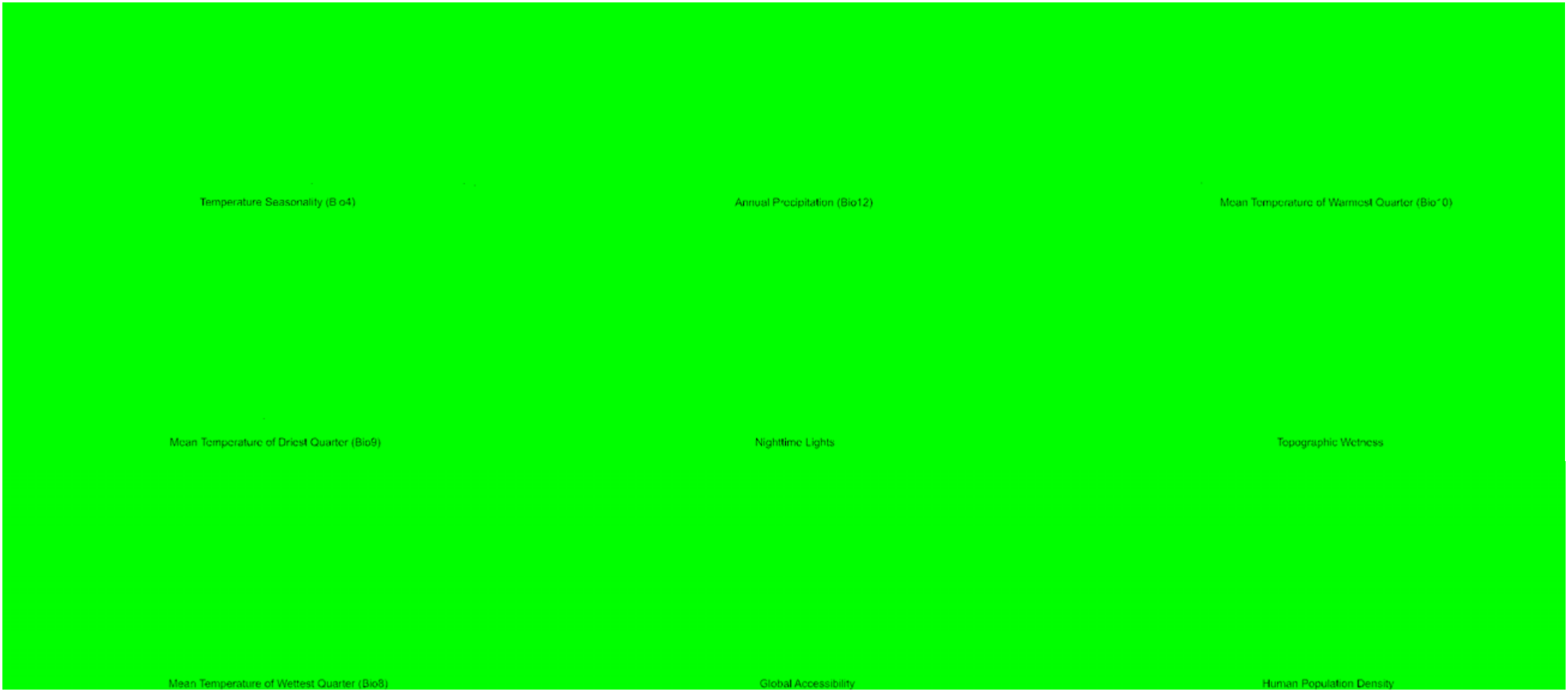
Response curves for the top candidate maxnet models. Nine variables are represented because top candidate models never included either enhanced vegetation index (EVI) or precipitation seasonality (Bio15).

**Figure S5.**
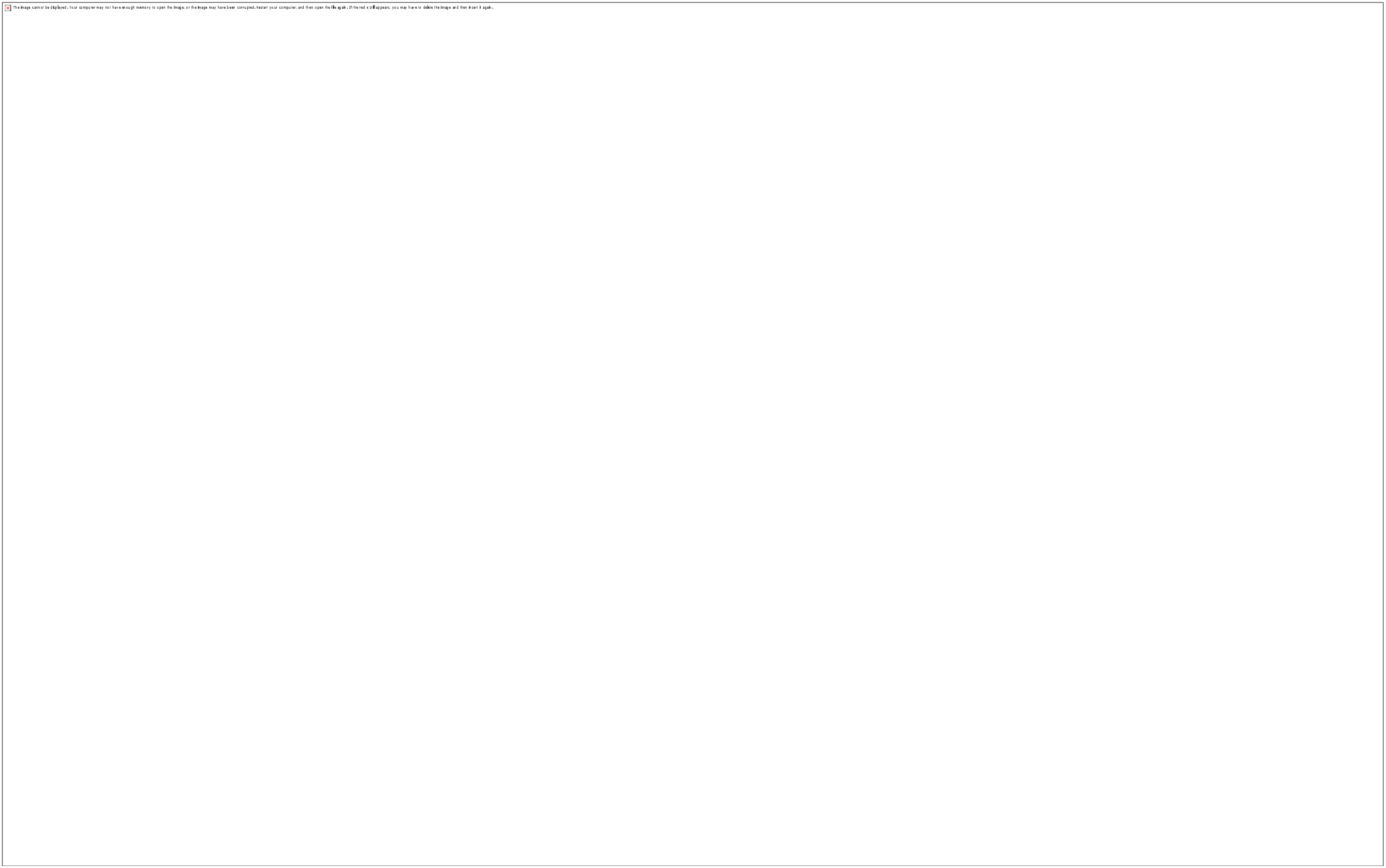
Response curves for top candidate glm models. Each of the 11 environmental variables used in final model selection (see main manuscript) were included in at least one of the final glm models (n=2).

**Figure S6.**
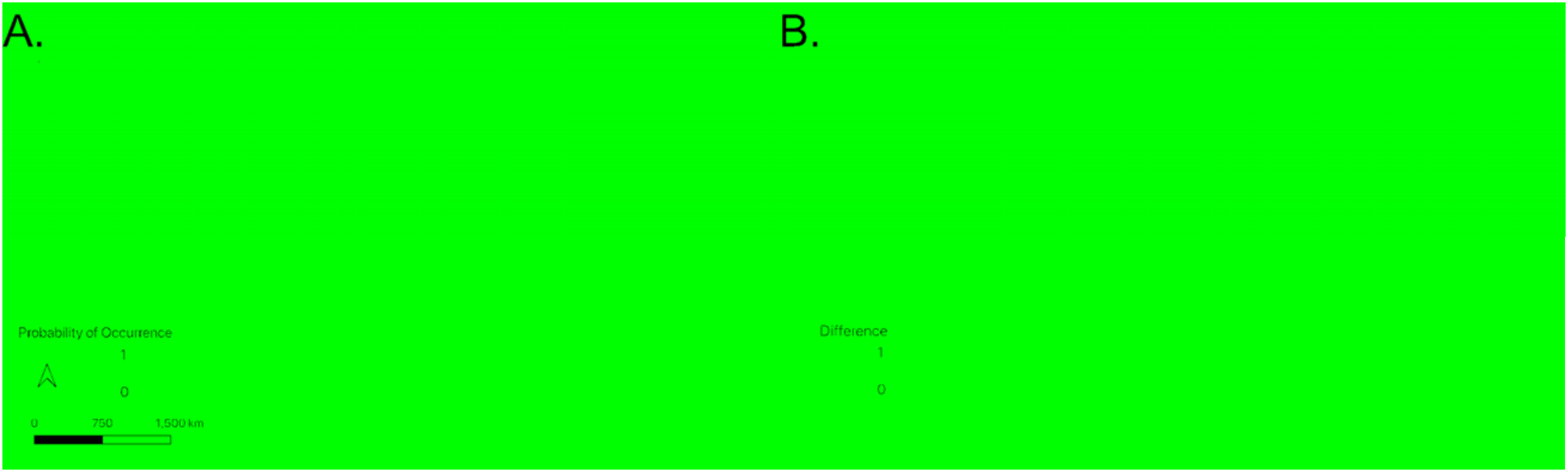
Mean consensus of top candidate maxnet models (n=7) with clamping applied to predictions in the New World (A). Under this parameter, all pixels that fall outside of the environment used to train the model are set to the max (or min) value of the pixels that were included in training. The difference between clamped predictions and those without clamping presented in the main manuscript (Fig. 2A) are depicted in (B).

**Fig S7.**
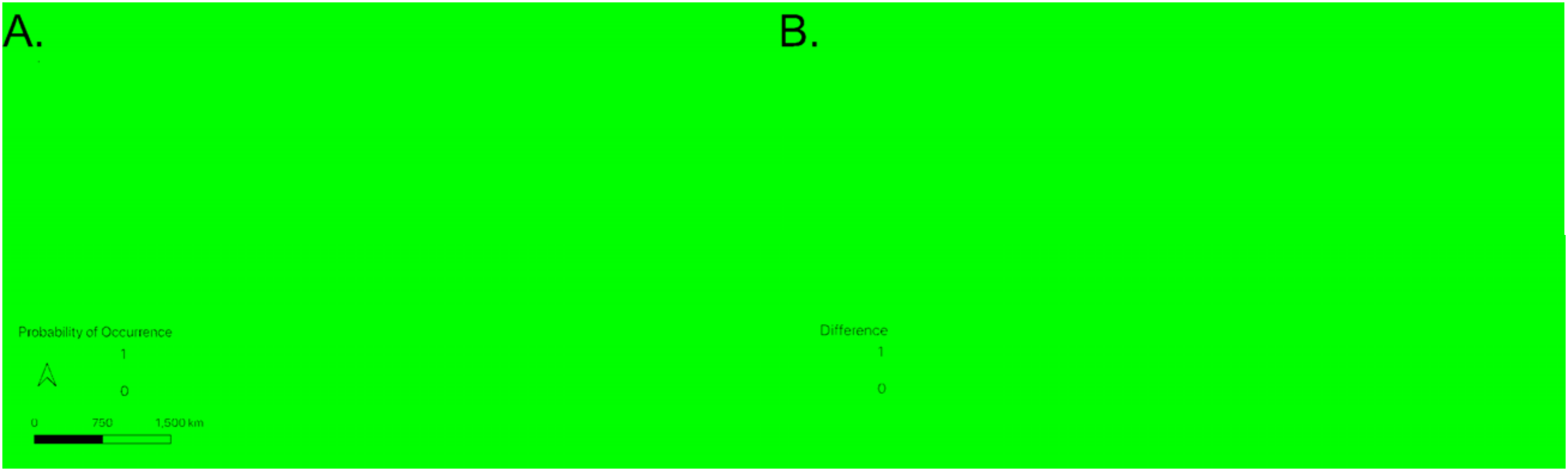
Mean consensus of top candidate maxnet models (n=7) with no extrapolation applied to predictions in the New World (A). Under this parameter, all pixels that fall outside of the environment used to train the model are excluded from predictions (e.g. the southern range of the map in central Mexico and Central America). The difference between restricted predictions and those with extrapolation that are presented in the main manuscript (Fig 2A) are depicted in (B).

**Fig S8.**
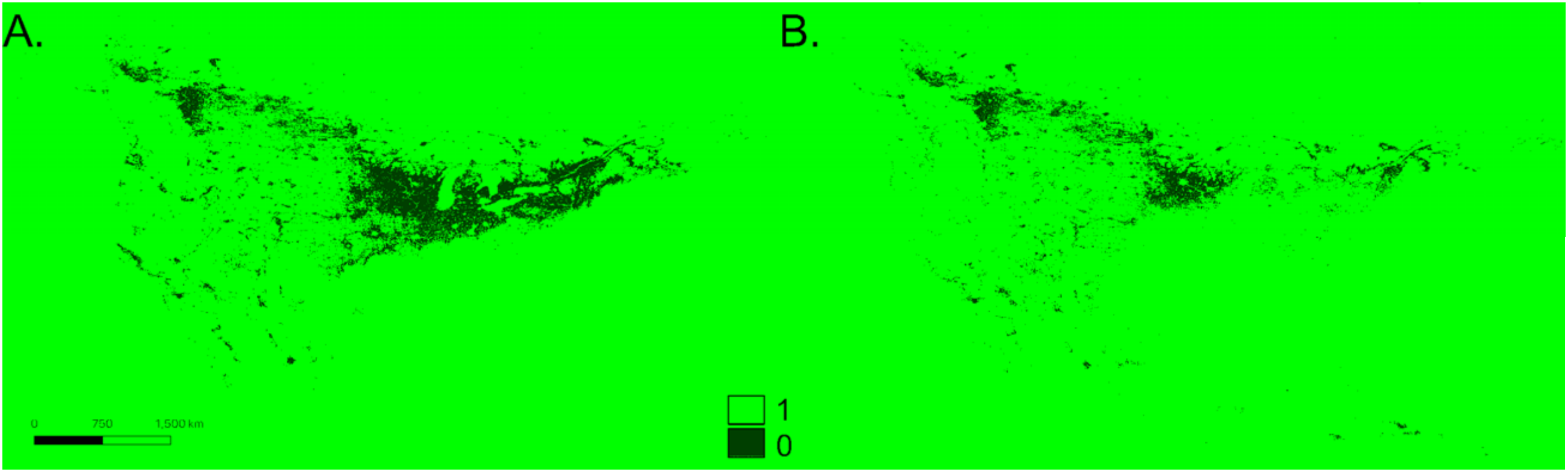
Discretized predictions of the top candidate models for maxnet (A, n=7) and glm models (B, n=2). These binary maps indicate regions that fell either above (1) or below (0) the threshold mean of each consensus map, calculated using a 10% error omission rate (the rate used during the model selection process).

